# Carrageenan-enabled Dynamic Multiphase Reaction System for One-pot RPA-CRISPR Detection of Respiratory Co-infections at Point-of-need

**DOI:** 10.64898/2026.12.09.26369901

**Authors:** Tingting Feng, Zipei Yu, Huiwen Wang, Chaoxing Liu, Zhaofan Luo, Changqing Yi

## Abstract

Integrating isothermal amplification with CRISPR systems offers immense potential for point-of-care testing (POCT), yet one-pot assays are frequently compromised by premature Cas activation. Herein, this study reports a carrageenan-enabled dynamic multiphase reaction system (DMRS) that resolves this incompatibility through a spatiotemporal dual safeguard mechanism. Spatially, carrageenan-induced viscosity gradient establishes a flexible phase separation between amplification and CRISPR phases. Temporally, carrageenan’s anionic polymer chains reversibly block the LbCas12a catalytic site, suppressing early cleavage until accumulating amplicons dynamically restore Cas12a activity. Integrating DMRS into a 3D-printed multi-channel microfluidic chip paired with a handheld smartphone-based device enables closed-tube, simultaneous detection of five pediatric respiratory pathogens within 40 min, namely, Respiratory Syncytial Virus (RSV), human rhinovirus (HRV), adenovirus (ADV), *Mycoplasma pneumoniae* (MP), and *Streptococcus pneumoniae* (SP). Clinical validation using 124 samples demonstrated a sensitivity of 96.97% and a specificity of 100% relative to standard qPCR. This simple, cost-effective, and sequence-independent platform provides a versatile solution for decentralized point-of-care diagnostics and epidemic surveillance in resource-limited settings.

## 1. Introduction

The SARS-CoV-2 pandemic has significantly heightened global vigilance on the surveillance and control of respiratory infections. Notably, with the relaxation of pandemic restrictions, the resurgence of clustered pneumonia cases, particularly within the pediatric population, has become a critical public health concern(Nygaard et al., 2024). This surge is largely attributed to an “immune debt”, an increased susceptibility resulting from prolonged reduced pathogen exposure during pandemic restrictions and compounded by the immature immune systems of children(Chen et al., 2025). Epidemiological evidence indicates a marked increase in both mono- and co-infections across bacteria, viruses, and atypical pathogens in the post-pandemic era(Wang et al., 2026). Therefore, efficient diagnostic strategies for rapid differentiation of multiple pathogens are essential to guide precision medicine and mitigate disease spread.

Quantitative polymerase chain reaction (qPCR) remains the gold standard for nucleic acid detection(Fang et al., 2025). However, its reliance on bulky thermocyclers and long turnaround times limits its use in point-of-care testing (POCT)(Xiao et al., 2022). Although isothermal amplification technologies, such as recombinase polymerase amplification (RPA) and loop-mediated isothermal amplification (LAMP), offer rapid alternatives with simple temperature-control requirements for POCT, their clinical utility is often limited by non-specific amplification, which can produce false-positive results(Kim et al., 2023; Munawar, 2022).

Molecular diagnostic methods based on clustered regularly interspaced short palindromic repeats (CRISPR) have garnered substantial attention for their potential to enhance diagnostic specificity(Kaminski et al., 2021; Wang et al., 2024). Particularly, effectors such as Cas12a use programmable CRISPR RNA (crRNA) to recognize target sequences and trigger collateral *trans*-cleavage of single-stranded DNA reporter. Integrating isothermal amplification with CRISPR systems significantly enhances the sensitivity and specificity of pathogen detection. Foundational platforms (e.g., SHERLOCK(Gootenberg et al., 2017), DETECTR(Chen et al., 2018), and HOLMES(Li et al., 2018)) are typically conducted with multi-step operation procedures. However, transferring isothermal amplification products to CRISPR system increases the operational complexity and the risk of aerosol contamination, hindering the development of POCT. One-pot assays resolve these procedural hurdles, yet they suffer from inherent incompatibility between the amplification and CRISPR detection systems. Early activated Cas effectors might cleave the amplification templates and primers, thereby impairing amplification efficiency(Liu et al., 2025).

In response to these challenges, studies have focused on system optimization and spatial/temporal separation strategies. System optimization rebalances competitive reactions by adjusting reagent ratios and buffer compositions(Li et al., 2021; Liu et al., 2022), optimizing primers and crRNAs(Lin et al., 2023), using suboptimal protospacer adjacent motifs (PAMs)(Lu et al., 2022), or adding chemical additives such as bovine serum albumin, trehalose, betaine, glycine, and non-ionic surfactants like polyvinylpyrrolidone(Liu et al., 2024; Yin et al., 2025). Alternatively, spatial/temporal separation strategies have proven to be more accessible solutions. For spatial separation, rigid separation employs microfluidics or devices to physically isolate, and external actuation, such as gravity(Zhu et al., 2023), centrifugation(Yin et al., 2024) capillarity(Nguyen et al., 2021), electrowetting(R. Xie et al., 2025), or magnetic force(Li et al., 2025). Another separation strategy, flexible separation, uses reagents like sucrose(Yin et al., 2020), glycerol(Lin et al., 2022), agarose(Zhao et al., 2024) and paraffin(S. Xie et al., 2025) to delay the interaction of incompatible systems by viscosity or density difference. Because proper RNA-protein complex (RNP) assembly is required for CRISPR activation, temporal separation strategies can be achieved by silencing crRNA (e.g., direct photolabile modifications in the spacer region(Hu et al., 2023) or direct repeat region of crRNA(Wang et al., 2025)) or Cas nuclease (e.g., inhibitor like heparin(Cheng et al., 2025), and engineered Cas variants(Tong et al., 2024)) within a homogeneous solution until desired timestamps. Despite significant performance, these one-pot detection systems still require complex devices, precise chemical modifications and cumbersome trial-and-error screening. Therefore, the development of a facile, cost-effective and universal one-pot system of isothermal amplification-CRISPR remains necessary.

Herein, this study reports a carrageenan-enabled dynamic multiphase reaction system (DMRS) integrated with a smartphone-based POCT platform for point-of-care testing (**Fig. 1**). The DMRS overcomes the inherent incompatibility between RPA and CRISPR-Cas12a detection through a novel dual safeguard mechanism. Spatially, carrageenan-induced viscosity gradient establishes a flexible phase boundary that isolates the two reactions. Temporally, carrageenan’s anionic polymer chains reversibly block the LbCas12a cleavage *via* electrostatic interactions and steric hindrance, preventing premature amplicon degradation until rising target concentrations trigger competitive activation (**Fig. 1a**). Capitalizing on this spatiotemporal modulation, we integrated the DMRS into a 3D-printed multi-channel microfluidic chip paired with a handheld smartphone-based device, enabling the closed-tube, simultaneous detection of five common pediatric respiratory pathogens (Respiratory Syncytial Virus (RSV), human rhinovirus (HRV), adenovirus (ADV), *Mycoplasma pneumoniae* (MP), and *Streptococcus pneumoniae* (SP)) within 40 minutes (**Fig. 1b**). Validated across 124 clinical specimens including co-infections, the platform achieved an overall diagnostic sensitivity of 96.97% and a specificity of 100%, closely matching standard qPCR. In essence, this study delivers a facile, cost-effective, and sequence-independent molecular diagnostic platform without requiring complex chemical modifications or mechanical valves, establishing a robust framework for decentralized self-testing and epidemic surveillance in resource-limited settings.

**Fig. 1:**
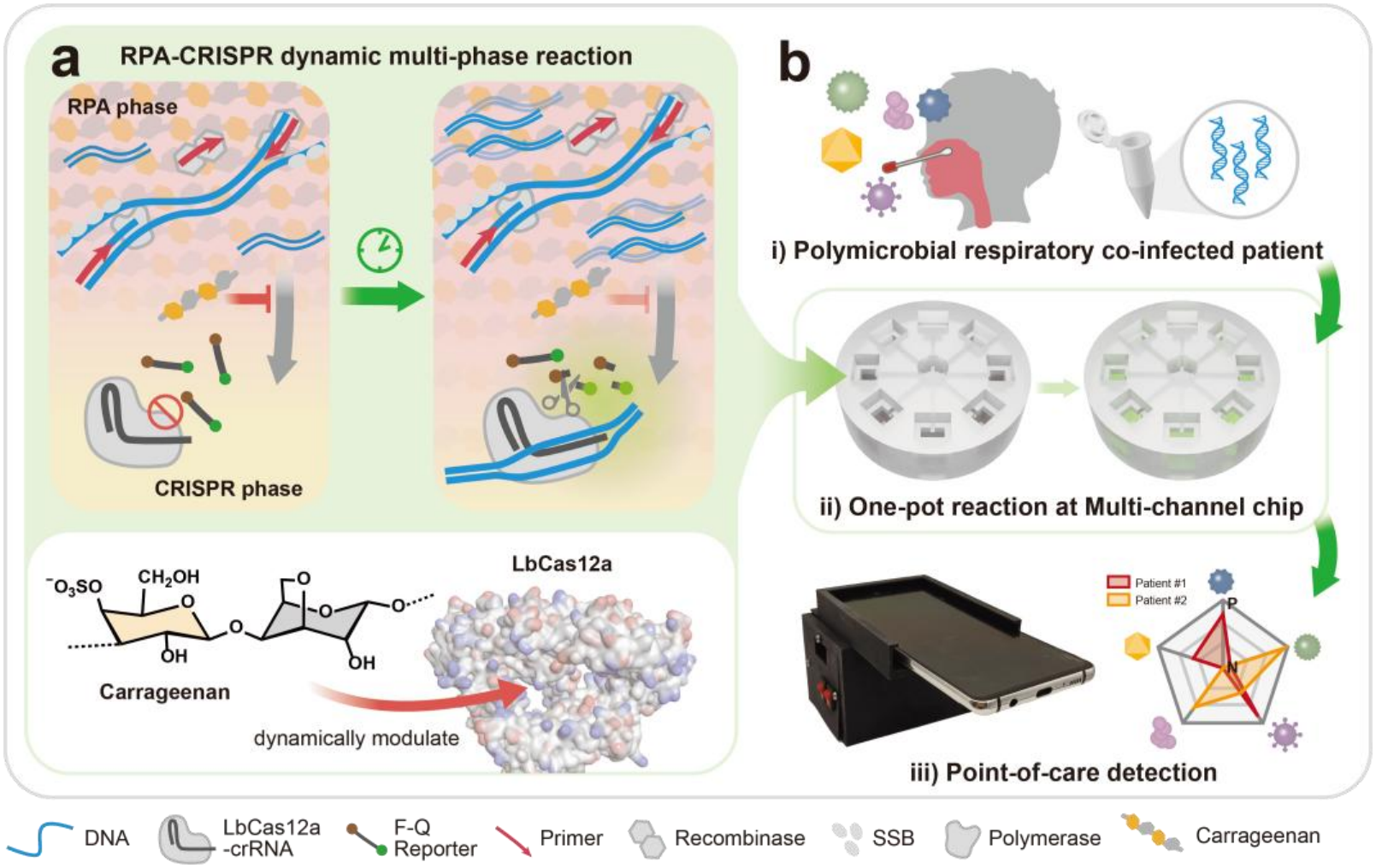
Schematic overview of the dynamic multiphase reaction system (DMRS) for point-of-care diagnosis of co-infections. **a** Carrageenan provides spatial and temporal separation by isolating the RPA phase and dynamically modulating LbCas12a to prevent premature cleavage during one-pot amplification. **b** Workflow for clinical diagnostics: (i) Swab samples from patients with respiratory infections are loaded into (ii) a 3D-printed multi-channel microfluidic chip, enabling (iii) closed-tube, smartphone-based multiplexed detection of five pediatric pathogens within 40 minutes.

## 2. Methods

### 2.1 The carrageenan-assisted One-pot RPA-CRISPR Assay

The carrageenan-assisted one-pot RPA-CRISPR assay was performed in a total volume of 25 μL consisting of a CRISPR phase and an RT-RPA phase. The CRISPR phase took up 8 μL (2 μL of 10× CutSmart buffer, 0.5 μL of 10 μM LbCas12a, 0.5 μL of 10 μM crRNA, 1 μL of 10 μM reporter and 4 μL of nuclease-free water), and was first placed at the bottom of the tube. The RT-RPA phase was prepared by reconstructing one RT-RPA lyophilised pellet with 13 μL mixture (0.5 μL of 1 w/v% carrageenan, 1 μL of 10 μM forward primer, 1 μL of 10 μM reverse primer and 10.5 μL of nuclease-free water), and then was carefully positioned above the CRISPR phase. To detect the sample, 3 μL of 280 mM magnesium acetate and 1 μL sample were added to the RT-RPA layer. The tube was then placed in a LongGene Q2000C Real-time qPCR System, incubated at 37 °C for 50 min, and the real-time fluorescence was recorded.

### 2.2 Clinical sample analysis using the DMRS-based POCT platform

For on-chip reaction, the RT-RPA and CRISPR phases except for target sample and magnesium acetate (total volume of 21 μL) were preloaded accordingly into the detection wells. Upon detection, 24 μL of the target sample was pre-mixed with 24 μL of 280 mM magnesium acetate. This mixture was then gently added to the central inlet to enable even distribution to each well. The chip was then sealed with adhesive film and put onto the pre-heated heating plate inside the dark box of the smartphone-based device for incubation at 37 °C for 40 min. Finally, the fluorescence was collected with a smartphone (SM-A5160, Samsung, Suwon, South Korea) upon excitation by LEDs. The photographing parameters were determined as: ISO: 200, Shutter Speed: 1/50, EV: -2.0, WB: 4000K. For quantitative analysis, the images were processed on ImageJ to calculate integral densities of each detection well.

## 3. Results

### 3.1 Design principle of the DMRS

A key challenge in developing universal one-pot RPA–CRISPR detection systems is to prevent premature activation of Cas12 cleavage activity from interfering with pre-amplification. To address this challenge, carrageenan was employed to engineer a flexible spatial separation within a single reaction vessel. As illustrated in **Fig. 2a**, the DMRS, in contrast to the conventional single-phase approach, is initially constructed with two distinct phases: an amplification phase premixing RPA reagent with carrageenan solutions, and a detection phase comprising the CRISPR system.

**Fig. 2:**
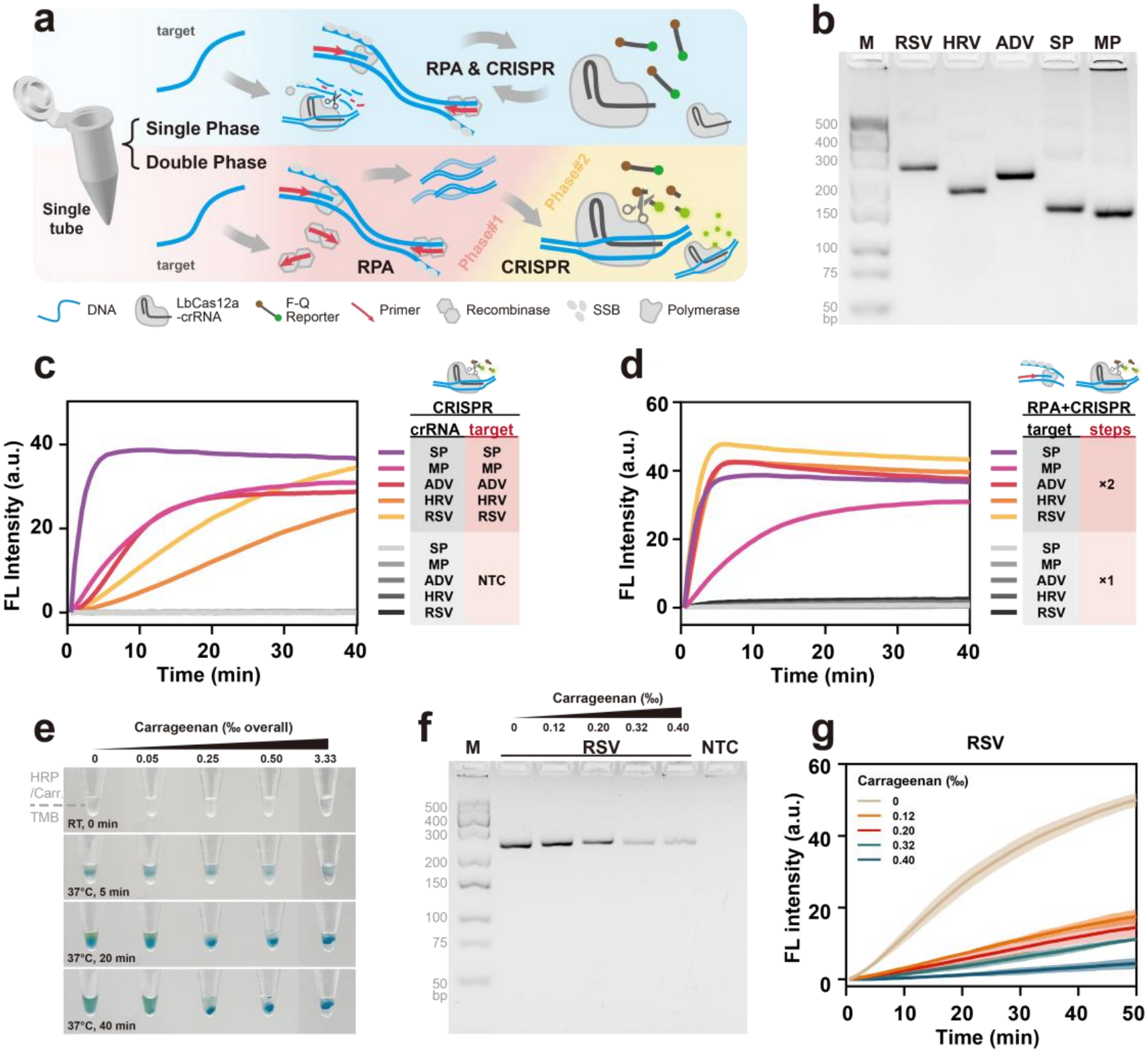
Feasibility verification of the DMRS. **a** Schematic comparison between the conventional one-pot RPA-CRISPR assay and the carrageenan-mediated one-pot RPA-CRISPR assay. **b** Verification of RPA amplification for the five pathogens. **c** Feasibility validation of the CRISPR-Cas12a system for the five pathogens. **d** Comparison of fluorescence signals between the two-step RPA-CRISPR assay and conventional one-pot RPA-CRISPR assay for the five pathogens. **e** Functional validation of phase separation and diffusion using an HRP-TMB colorimetric reaction. When the HRP diffuses into the bottom phase, the colorless TMB solution turns blue due to the efficient catalysis of TMB by HRP. **f** Gel electrophoresis analysis assessing the impact of different carrageenan concentrations on the RPA amplification efficiency. **g** The effect of varying carrageenan concentrations on the trans-cleavage activity of LbCas12a. Error bars represent mean ± SD (*n* = 3).

It was hypothesized that carrageenan could provide a semi-independent reaction environment for RPA through a dynamic confined spatial framework formed by crosslinking between adjacent spiral chains (Udo et al., 2023). At the preliminary stage of the reaction, carrageenan establishes a viscosity gradient between RPA and CRISPR systems within a single tube, thereby achieving a flexible spatial separation. This spatial separation postpones the contact between these two phases. In the meantime, carrageenan’s anionic polymer chains reversibly block the LbCas12a cleavage *via* electrostatic interactions and steric hindrance. This dual-safeguard mechanism delicately prevents early cleavage of amplification products and primers. As RPA reaction proceeds, amplicons accumulate continuously which subsequently triggers a concentration gradient effect, resulting in spontaneous diffusion of amplicons into the CRISPR phase and gradual activation of the Cas12a’s activity. This process can be regarded as a temporal separation effect created by carrageenan.

### 3.2 Verification of the DMRS

Firstly, RPA and CRISPR reactions were evaluated separately to verify the DMRS strategy. Specific RPA primers and crRNAs were designed for five common pediatric respiratory pathogens: RSV, HRV, ADV, MP, and SP(Hu et al., 2025; Li et al., 2022; Tan et al., 2024) (**Table S1-3**). Agarose gel electrophoresis results confirmed that all five targets were successfully amplified (**Fig. 2b and Fig. S1**). Meanwhile, compared with the non-target control (NTC) groups, only those groups containing specific target-crRNA binding showed a marked enhancement of fluorescence intensities, demonstrating a high specificity of the CRISPR reaction without cross-reactivity (**Fig. 2c and Fig. S2**).

Subsequently, two-step RPA-CRISPR assay and conventional one-pot RPA-CRISPR assay were evaluated in parallel. As shown in **Fig. 2d**, the fluorescence results confirmed high efficiency of the two-step assay, and then the primer pairs with highest fluorescence signal were prioritized for subsequent detection (**Fig. S3**). Notably, the cleavage of the target substrates by the undesired premature activation of Cas effectors resulted in no obvious fluorescent signals being observed for the conventional one-pot RPA-CRISPR method.

Based on the above results, the horseradish peroxidase (HRP)-tetramethylbenzidine (TMB) chromogenic reaction was designed to validate the flexible phase separation and dynamic diffusion mechanism. In this experiment, HRP solution containing varying concentrations of carrageenan was used to mimic the amplification system (top phase), and TMB solution acted as the detection system (bottom phase). Based on the fact that TMB produces a blue product when catalyzed by HRP, this experiment can be used to investigate the phase separation behavior of carrageenan solutions at different concentrations, as well as the effect of carrageenan concentration on the dynamic diffusion of components between the two phases. As shown in **Fig. 2e**, the carrageenan-HRP mixture and the TMB solution initially formed spatially separated phases, with no immediate reaction between HRP and TMB. After incubation at 37°C for 40 minutes, carrageenan concentration of 0.25‰ achieved a desired balance of separation and diffusion. Specifically, carrageenan at lower concentrations failed to establish an effective flexible spatial separation, leading to subsequent over-reaction (manifested as an undesirable yellowing instead of the target blue color). In contrast, carrageenan at higher concentrations resulted in excessively rigid phase separation, which hindered the dynamic mass transfer between the two phases. Taken together, these results suggested that the inclusion of carrageenan delayed the coalescence of the two phases without compromising ultimate fusion, a concept analogous to a flexible spatial separation strategy.

Given that this study aims to establish a one-pot RPA-CRISPR detection platform, a prerequisite is to determine whether carrageenan interferes with RPA or subsequent CRISPR reaction. Agarose gel electrophoresis revealed that RPA amplification remained relatively robust up to a carrageenan concentration of 0.20‰, only with band intensity slightly diminishing at higher concentrations (**Fig. 2f**). Differently, the introduction of the same concentration gradient of carrageenan to the CRISPR reaction led to a clear concentration-dependent suppression of the fluorescence signal (**Fig. 2g**). Although the underlying mechanism remains to be elucidated, this inhibition presents an opportunity for temporal regulation. We envision that integrating this temporal regulation effect with the aforementioned spatial separation could establish a dual-gate control mechanism, thereby optimizing the one-pot RPA-CRISPR platform (**Fig. 2a**).

### 3.3 Mechanistic investigation of carrageenan-mediated modulation of CRISPR/Cas12a kinetics

Analysis of the kinetic mechanism of LbCas12a suggests two possible mechanisms by which carrageenan may inhibit the CRISPR reaction: (i) Hypothesis I: Carrageenan disrupts the assembly of the Cas12a-crRNA complex (RNP), resulting in the inability to specifically recognize targets and thereafter activate the cleavage activity of LbCas12a; or (ii) Hypothesis II: Carrageenan permits RNP assembly but hinders the subsequent target loading, impeding the formation of the crRNA-DNA heteroduplex and the requisite R-loop structure, thus disrupting the activation of both *cis*- and *trans*-cleavage activities of LbCas12a (**Fig. 3a-i**).

**Fig. 3:**
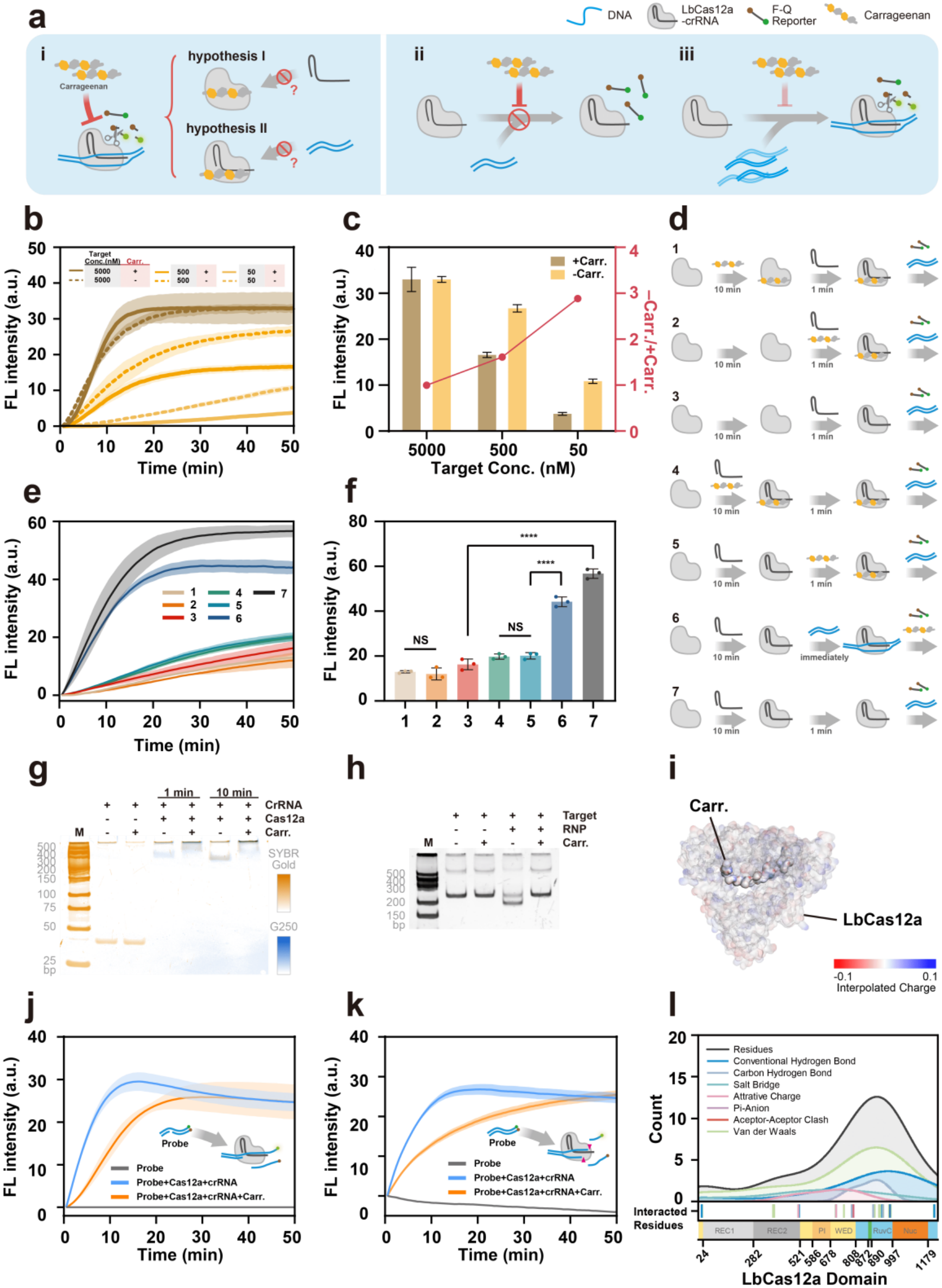
Mechanistic investigation of carrageenan-mediated modulation of CRISPR-Cas12a kinetics. **a** Schematic illustration of the proposed mechanisms. (i) Two hypotheses regarding the inhibitory effect of carrageenan. (ii) Schematic depicting carrageenan-mediated inhibition of CRISPR activation during the initial stage of RPA amplification. (iii) Schematic showing the restoration of LbCas12a activity until sufficient amplicon accumulation. **b** Real-time fluorescence kinetics showing the impact of carrageenan on CRISPR system at three different target concentrations. **c** Comparison of the inhibition rate of carrageenan on CRISPR system across three target concentrations. **d** Schematic of order-of-addition experiments to pinpoint the exact step influenced by carrageenan. **e**, **f** Kinetic amplification curves (**e**) and corresponding end-point fluorescence intensity (**f**) for the seven experiment groups. **g** EMSA investigates whether carrageenan disrupts RNP complex assembly. **h** PAGE analysis of carrageenan-mediated inhibition of CRISPR-Cas12a cis-cleavage activity. RPA products and crRNA of RSV were used for the concept proof. **i** Molecular docking simulation illustrating the interaction between carrageenan and LbCas12a. **j** Split-target probe assay investigating the effect of carrageenan on target loading. **k** Target probe assay assessing the impact of carrageenan on the *cis*-cleavage activity of LbCas12a. **l** Statistical analysis of the interaction forces between carrageenan and LbCas12a protein residues. Data are presented as mean ± SD (*n* = 3). **** *P* < 0.0001; NS, not significant (two-tailed Student’s *t*-test).

Intriguingly, preliminary assays revealed that the inhibitory effect of carrageenan on the CRISPR reaction is strictly dependent on target concentration (**Fig. 3b, c**). Significant inhibition was observed at lower target concentrations, while this inhibition was effectively abolished when the target concentration increased. This concentration-dependent modulation implies that carrageenan temporarily suppresses LbCas12a activity during the early amplification stage, thereby protecting the limited initial products from being prematurely cleaved (**Fig. 3a-ii**). As the RPA reaction progresses, amplicons accumulation leads to abrogate the carrageenan-induced inhibitory effect on LbCas12a, thereby restoring its cleavage activity (**Fig. 3a-iii**).

To validate possible mechanisms, a seven-group comparative assay was designed (**Fig. 2d**). In this design, CRISPR reaction was segmented into pre-incubation stage (10 min) and post-activation stage (1 min). The temporal addition of crRNA, target and 0.25‰ carrageenan was controlled. As shown in **Fig. 3e** and **3f**, compared to the carrageenan-free control (Group 7), the addition of carrageenan resulted in consistent inhibition across Groups 1–5, regardless of whether it was introduced at the pre-incubation stage or the activation stage. Comparisons between Groups 1 vs. 2 and Groups 4 vs. 5 indicate that the duration of carrageenan incubation with LbCas12a or RNP is not the critical determinant of inhibition. Concurrently, results of Electrophoretic Mobility Shift Assay (EMSA) demonstrated that LbCas12a successfully bound crRNA to form high-molecular-weight complexes—evidenced by retarded migration in the PAGE gel—regardless of whether carrageenan was added at the pre-incubation stage or the activation stage (**Fig. 3g**). All these results indicated that carrageenan may not disrupt RNP assembly.

However, the experiment results can be significantly affected by whether matured RNP complex assembly is pre-formed or not (Group 7 vs. Group 3). As designed in both Group 5 and Group 6, the mature RNPs had already formed but the temporal addition of carrageenan differed between the two groups. The fluorescence intensity of Group 6 (dark blue curve in **Fig. 3e**) was significantly higher than that of Group 5, indicating that pre-incubation of RNP with carrageenan prevents the binding of the target to RNP and thereafter inhibits the activation of Cas. For further validation, a split-target probe assay was designed. **Table S4** provides the sequence information of this assay, while the inset of **Fig. 3j** illustrates the assay principle. With a split non-target strand (NTS), binding to the RNP complex causes spacer-region-only NTS to dissociate without *cis*-cleavage, thereby separating the fluorophore and quencher groups and significantly increasing fluorescence intensity. Obviously, compared with the control group, the addition of carrageenan significantly prolonged the time required for fluorescence to reach a plateau (**Fig. 3j**), confirming that the target loading step is hindered by carrageenan.

Then, the effect of carrageenan on the subsequent *cis*-cleavage potency of the LbCas12a is systematically evaluated using another specifically designed target probe. **Table S5** provides the sequence information of the probe, while the Inset of **Fig. 3k** illustrates the assay principle. When the probe was cleaved into two segments by LbCas12a *cis*-cleavage after successful RNP-target formation, the fluorophore and quencher labelled segments were too short to stay stable dsDNA, and thereby separated to generate a significant fluorescence signal. Results revealed that the addition of carrageenan led to a delay in the onset of the fluorescence plateau (**Fig. 3k**) and an inhibition in the degradation of target bands in PAGE analysis (**Fig. 3h**) as well, confirming the suppression of *cis*-cleavage of LbCas12a by carrageenan.

Experiment results above align more closely with Hypothesis II. To further explore the underlying inhibitory mechanism, molecular docking simulations were performed to quantify the interaction forces between LbCas12a and carrageenan. The results identified the RuvC domain of LbCas12a as the primary binding site for carrageenan (**Fig. 3i**, **Fig. 3l**). We postulate that the RuvC domain, the catalytic center responsible for sequential *cis*- and *trans*-cleavage activities(Swarts and Jinek, 2019), was occupied by the anionic linear polysaccharide chains of carrageenan *via* electrostatic interactions (**Fig. S4-5**). This blockade of LbCas12a’s catalytic domain likely hinders conformational transitions required for target loading and cleavage. By delaying the onset of trans-cleavage until sufficient amplicon accumulation, this transient suppression creates a temporal separation that underpins the superior compatibility of the carrageenan-mediated one-pot RPA-CRISPR system.

### 3.4 Validation of the carrageenan-mediated one-pot RPA-CRISPR assay

Taking advantage of the unique properties of spatial and temporal separation afforded by carrageenan, this study aimed to simultaneously harness these dual functionalities within a single tube to address the incompatibility of the conventional one-pot RPA-CRISPR assay. Given that carrageenan exerts negligible interference on RPA amplification within a specific range (**Fig. 2f**) yet significantly modulates LbCas12a cleavage activity (**Fig. 2g**), the DMRS is established by pre-mixing carrageenan with RPA components to constitute the amplification phase, while the CRISPR components form a distinct detection phase.

The working principle of DMRS is illustrated in **Fig. 4a**: (i) Carrageenan creates a flexible spatial separation between the amplification and detection phases. The amplification reaction is initiated once the target is introduced into the amplification phase. (ii) During the early stage of amplification, the cleavage activity of LbCas12a is sequestered by carrageenan, thereby preventing the premature consumption of amplicons. (iii) As the reaction progresses, RPA amplicons accumulate and dynamically diffuse into the detection phase driven by the concentration gradient. These amplicons compete with carrageenan for the LbCas12a active site, thereby relieving the inhibition and restoring cleavage activity.

**Fig. 4:**
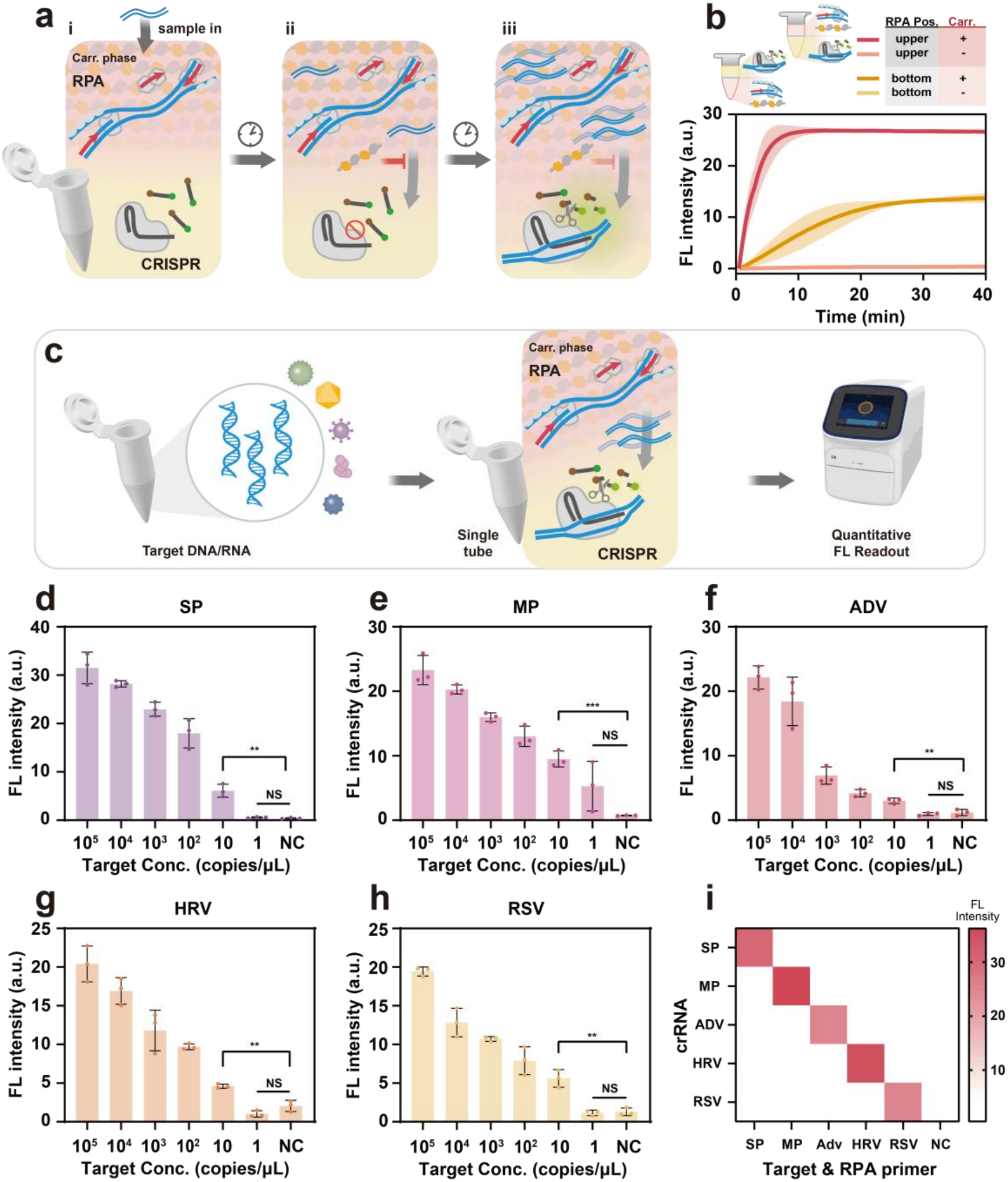
Establishment of the carrageenan-mediated one-pot RPA-CRISPR assay. **a** Schematic illustration of the methodological principle underlying the dynamic multiphase system. **b** Real-time fluorescent intensities of the DMRS system with different positions of amplification and detection phases. **c** Workflow diagram of the carrageenan-mediated one-pot RPA-CRISPR assay. **d**–**h** Sensitivity analysis for the five pathogens. Error bars represent mean ± SD (*n* = 3). Statistical significance was determined using a two-tailed Student’s *t*-test: NS, *P* > 0.05; ** *P* < 0.01; *** *P* < 0.001. **i** Specificity analysis of the carrageenan-mediated one-pot RPA-CRISPR assay.

The position of amplification and detection phase was also evaluated for the optimal detection efficiency. As shown in **Fig. 4b**, a higher fluorescent intensity was observed when amplification phase was located on the upper layer rather than detection phase. We speculate that the synergistic effect of both gravity and concentration gradients facilitates the directed migration of amplicons into the detection phase, thereby enabling the sequential triggering of CRISPR detection. Consequently, the optimal spatial layout of the one-pot RPA-CRISPR assay is finalized with the amplification phase positioned in the upper layer and the detection phase anchored at the bottom layer. After optimizing other critical experimental parameters and establishing the standard detection workflow (**Fig. S6 and Fig.4c**), the sensitivity of the carrageenan-mediated one-pot RPA-CRISPR assay was examined using serial dilutions of simulated samples of the five target pathogens. As shown in **Fig. 4d–h**, all five target pathogens could be detected at concentrations as low as 10 copies/μL. Specificity assays demonstrated that fluorescence signals were generated exclusively in the presence of the specific target, its corresponding primers and crRNA. No cross-reactivity was observed among different pathogens, confirming the high specificity of the carrageenan-mediated one-pot RPA-CRISPR assay (**Fig. 4i and Fig. S7**).

### 3.5 Multiplex pathogen detection using the DMRS-based POCT platform

To facilitate rapid, simultaneous detection for single or co-infections of common pediatric respiratory pathogens at point-of-needs, we have also developed a smartphone-based portable device which can accurately collect fluorescence signal and maintain stable temperature (**Fig. 5a**), as well as an eight-channel microfluidic chip which was designed to integrate the DMRS method (**Fig. 5b and Fig. S8**). Five chambers on the chip were designated for the simultaneous detection of RSV, HRV, ADV, MP, SP, leaving three chambers for controls. The chip incorporates an internal positive control targeting the human housekeeping gene GAPDH to monitor detection efficiency, thereby preventing false negatives. Additionally, a negative control (without primers and crRNA) and a blank control were included to calibrate background signals. As demonstrated by the injection of yellow dye through the central inlet, the sample was efficiently distributed to all eight peripheral chambers (image iii of **Fig. 5b**). Subsequently, the uniformity of sample distribution and fluorescence detection performance were examined. After being loaded with sodium fluorescein *via* the central inlet, the chip was inserted into the smartphone-based device for fluorescence signal collection. The results confirmed the consistency of fluorescence intensity among all eight detection chambers on the same chip, as evidenced by an RSD of 4.83% across eight chambers (**Fig. 5c**). Another key function of the smartphone-based device is to provide appropriate temperature. When the temperature was set to 37 °C, the temperature within all detection chambers was stably maintained at 37.39 ± 1.32 °C with an RSD of 3.52% for 40 minutes (**Fig. S9**). This result suggests that the device can provide excellent thermal stability, meeting the optimal thermal requirements for isothermal amplification assay.

**Fig. 5:**
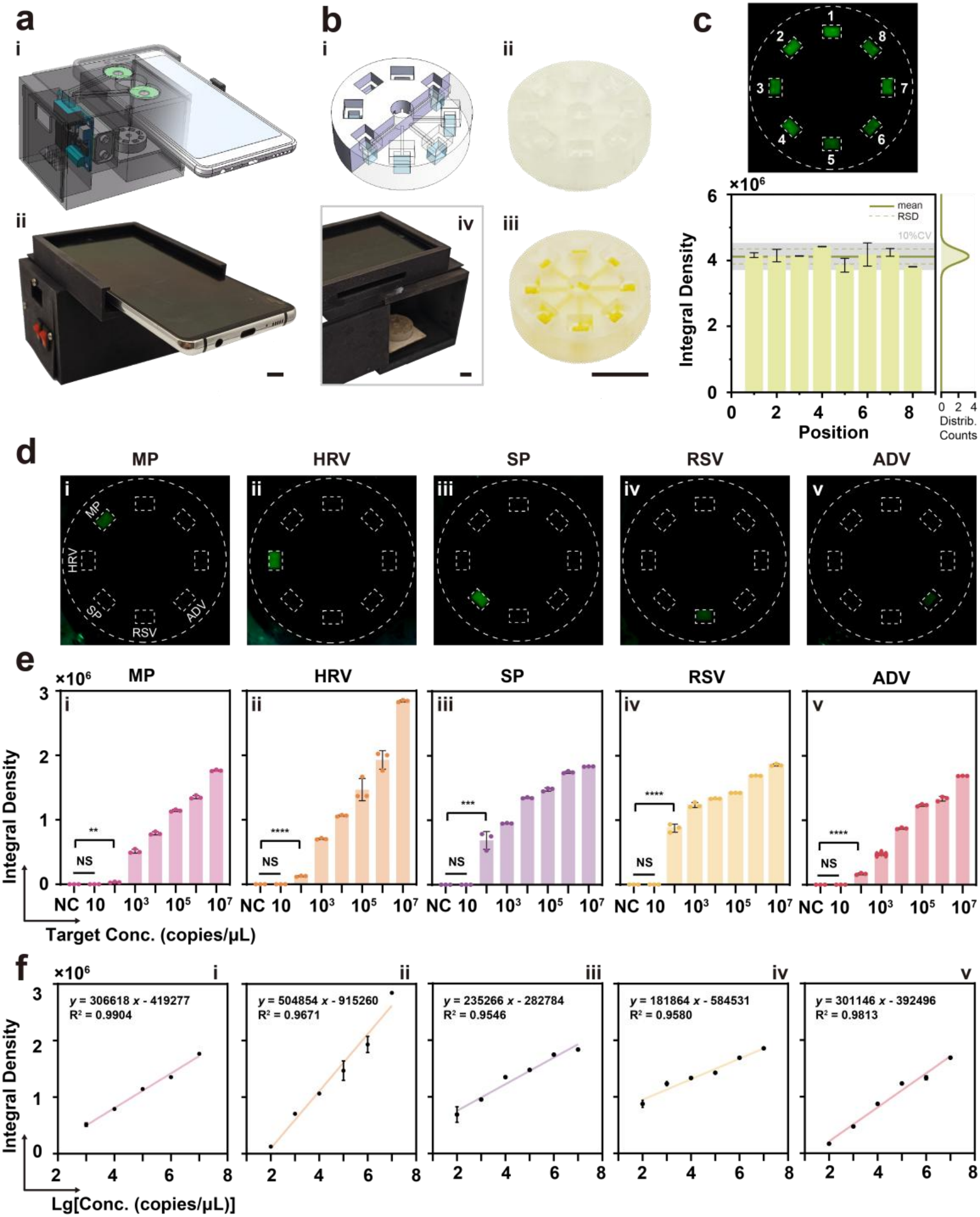
Establishment of the DMRS-based POCT platform. **a** Schematic illustration (i) and photograph (ii) of the smartphone-based portable detection device (scale bar: 1 cm). **b** (i) Cross-sectional schematic of the eight-channel microfluidic chip pre-loaded with reagents. Photographs of the chip before (ii) and after (iii) reagents loading. (iv) Photograph of the reaction process within the device (scale bar: 1 cm). **c** Assessment of fluorescence signal uniformity across eight detection chambers. **d** Representative fluorescence images showing the detection of corresponding simulated samples using the DMRS-based POCT platform. **e**, **f** Sensitivity analysis (**e**) and corresponding standard curves (**f**) for simulated sample detection using the DMRS-based POCT platform. Data are presented as mean ± SD (*n* = 3). Statistical significance was determined using a two-tailed Student’s *t*-test: NS, *P* > 0.05; ** *P* < 0.01; *** *P* < 0.001; **** *P* < 0.0001.

The performance of the smartphone-based device integrated with the microfluidic chip was evaluated using the simulated samples. To this end, each chamber of the chip was pre-loaded with the specific CRISPR detection phase components at its bottom, followed by the addition of the respective RPA amplification phase components premixed with carrageenan. Then, samples were loaded *via* the central inlet of the chip, and the chip was allowed to react in the device at 37 °C for 40 mins. Fluorescence images acquired by the device showed distinct green fluorescence solely in the target chamber which was pre-loaded with corresponding primer and crRNA (**Fig. 5d**), indicating excellent specificity. Additionally, the sensitivity of the POCT platform was evaluated using serial dilutions of simulated samples, and the results revealed a lowest detectable concentration of 100 copies/μL for all five pathogens (**Fig. 5e**). A robust linear correlation between target concentration and integral density was observed in the range of 10²–10⁷ copies/μL for HRV, SP, RSV, and ADV, and 10³–10⁷ copies/μL for MP (**Fig. 5f**).

### 3.6 Clinical validation of the DMRS-based POCT platform

The practicality of the DMRS-based POCT platform was further evaluated using 124 clinical specimens, comprising 106 oropharyngeal swabs (including 12 co-infection cases) and 18 sputum samples. Standard RPA was employed for DNA pathogens (SP, MP and ADV), while RT-RPA was utilized for RNA viruses (RSV and HRV). All clinical samples were analyzed using the DMRS-based POCT platform and quantitative real-time PCR (qPCR) in parallel. Heatmap analysis revealed a high concordance between the POCT platform and qPCR for mono-infection samples (**Fig. 6a**). Using qPCR-defined pathogen presence or absence as the reference standard and classifying POCT results as positive or negative, the platform achieved a sensitivity of 96.55% (true-positive rate) and a specificity of 100% (true-negative rate) for mono-infection samples (**Fig. S10**). Receiver operating characteristic (ROC) curve analysis yielded area under the curve (AUC) values exceeding 0.93 for all five pathogens (**Fig. 6b**). Only three false-negative cases were observed: two SP samples (No. 3 and No. 7) and one ADV sample (No. 2). The false-negative result for SP-positive samples can be plausibly attributed to nucleic acid degradation induced by repeated liquefaction procedures and successive freeze-thaw operations, whereas the detection failure of the ADV-positive sample is presumably due to nucleic acid degradation in the weakly positive sample and gene mutations in its target sequence.

**Fig. 6:**
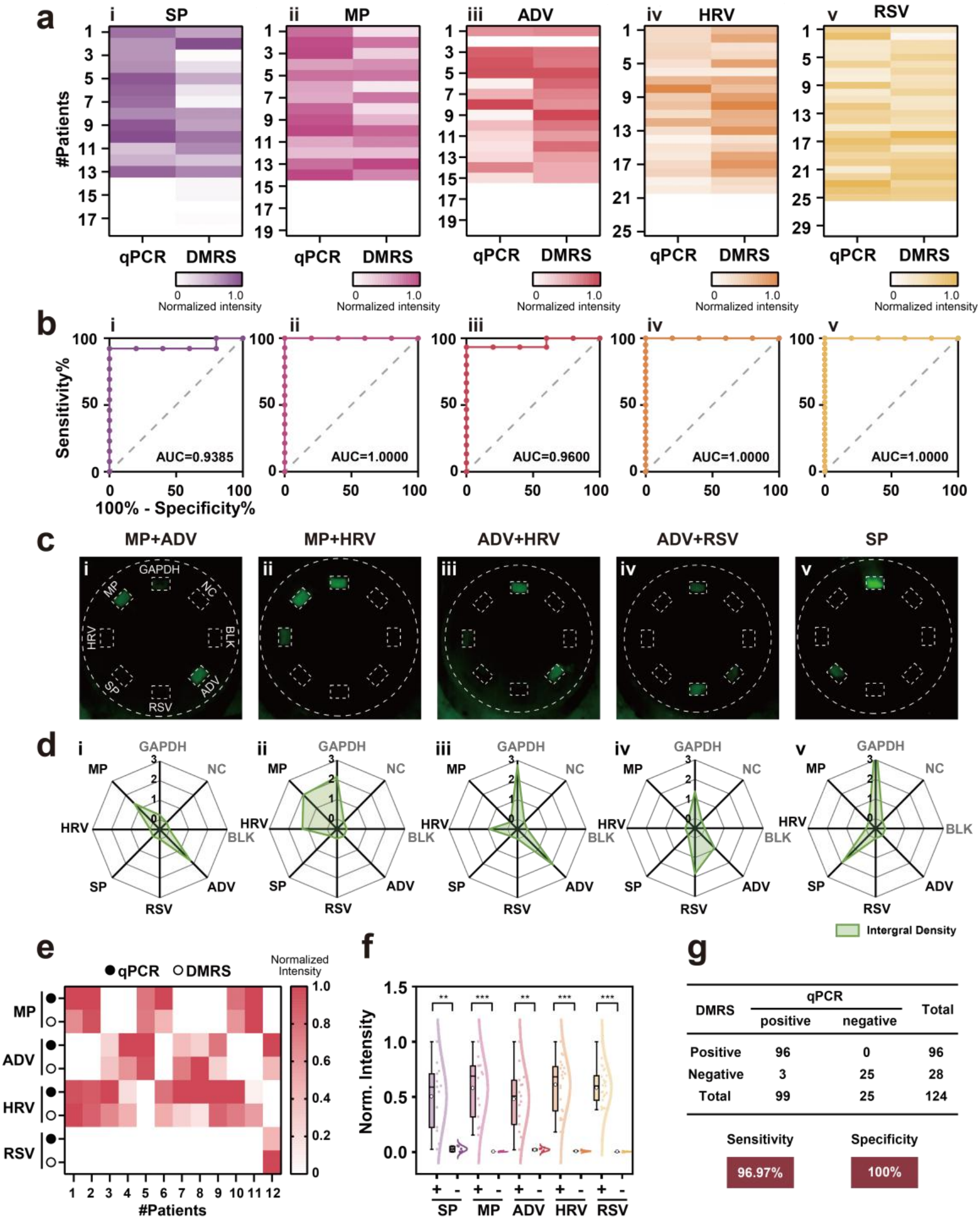
Clinical sample analysis using the DMRS-based POCT platform. **a** Heatmap comparison of detection results between qPCR and the POCT platform for mono-infection clinical samples. **b** ROC curve analysis for the detection of SP, MP, ADV, HRV, and RSV in clinical samples. **c**, **d** Representative fluorescence images of the microfluidic chips showing the detection of co-infection samples using the POCT platform (**c**) and corresponding quantitative radar plots (**d**). Panels (i–iv) represent co-infection cases, Panels (v) represents mono-infection cases. **e** Heatmap comparison of detection results between qPCR and the POCT platform for co-infection samples. **f** Comparison of signal intensities between positive and negative clinical samples for five pathogens. Statistical significance was determined using a two-tailed Student’s *t*-test: ** *P* < 0.01; *** *P* < 0.001. **g** Summary of the clinical validation of the POCT platform in terms of sensitivity and specificity.

The design of the 8-channel microfluidic chip enables the POCT platform simultaneously detect multiple respiratory pathogens. As shown in **Fig. 6c (i–iv)**, the POCT platform successfully identified all co-infections. The radar plots clearly distinguish different infection patterns, where specific protrusions correspond to strong fluorescence signals (**Fig.6d**). Comparison of POCT detection results with qPCR results for the 12 co-infection cases also revealed high consistency (**Fig. 6e**), confirming the platform’s capability for simultaneous detection of multiple respiratory pathogens.

Taken together, statistically significant signal differences were observed between positive and negative groups for all targets (**Fig. 6f**). Across all 124 validated clinical samples, the DMRS platform achieved an overall diagnostic sensitivity of 96.97% and a specificity of 100% (**Fig. 6g**). All the above results validate the platform’s excellent robustness and practicality for rapid on-site screening of pediatric respiratory pathogens. In conclusion, the carrageenan-assisted DMRS-based POCT platform offers simplicity and versatility, holding significant potential for the simultaneous, rapid, and multiplexed detection of pediatric respiratory pathogens.

## 4. Conclusions

In summary, this study developed a universal carrageenan-mediated dynamic multiphase reaction system (DMRS). Based on distinctive viscosity and anionic linear polysaccharide properties of carrageenan, this strategy establishes a spatiotemporal dual safeguard mechanism to overcome the incompatibility between RPA and CRISPR detection in a single tube. A portable device incorporating an eight-channel chip also enables simultaneous detection of five pediatric respiratory pathogens. In an evaluation of 124 clinical samples, the platform achieved an overall diagnostic sensitivity of 96.97% and specificity of 100% compared with standard qPCR. This platform offers a versatile foundation for rapid, closed-tube molecular diagnostics in decentralized and resource-limited settings.

## CRediT authorship contribution statement

Tingting Feng: Writing - Original draft preparation, Validation, Methodology, Investigation. Zipei Yu: Writing - Original draft preparation, Visualization, Methodology, Investigation. Huiwen Wang: Methodology, Validation. Chaoxing Liu: Writing - Reviewing and Editing, Supervision. Zhaofan Luo: Supervision, Resources, Funding acquisition. Changqing Yi: Writing - Reviewing and Editing, Supervision, Funding acquisition

## Acknowledgments

National Key Research and Development Program of China (2022YFE0201800), Fundamental Research Funds for the Central Universities (Sun Yat-sen University, 24xkjc025), Zhuhai Industry-Academia-Research Collaboration Project (23200004002700), ZHONGNANSHAN Medical Foundation of Guangdong Province (ZNSXS-20250060), and Funding of Shenzhen Clinical Research Center for Gastroenterology (Gastrointestinal Surgery) (LCYSSQ20220823091203008)

## Data availability statement

All data are available from the corresponding authors upon reasonable request.

