## Supplementary Information for "Carrageenan-enabled Dynamic Multiphase Reaction System for One-pot RPA-CRISPR Detection of Respiratory Co-infections at Point-of-need"

<u>Supporting Information</u>

E-mail addresses: liuchx69@mail.sysu.edu.cn (Chaoxing Liu)

E-mail addresses: luozhaofan@sysush.com (Zhaofan Luo)

E-mail addresses: yichq@mail.sysu.edu.cn (Changqing Yi)


**This file includes:**

Supplementary Experimental Section

Supplementary Figures (Supplementary Fig. 1 to 10)

Supplementary Tables (Table S1 to 5)

References

### 1. Supplementary Experimental Section

#### 1.1 Materials

All sequences including DNA, RNA and plasmids in this research were synthesized by Sangon Biotech (Shanghai, China). Detailed sequence information is provided in **Table S1-5**. RT-RPA lyophilized pellets and magnesium acetate solution (280 mM) were obtained from Keer Life (Suzhou, China). LbCas12a, ssDNA reporter and 10× HOLMES reaction buffer were purchased from Tolo Biotech (Shanghai, China). CutSmart buffer, Isothermal Amplification buffer, NEBuffer r2.0 and r2.1 buffer were purchased from New England Biolabs (Ipswich, MA). κ-carrageenan and sodium fluorescein were purchased from Macklin Biochemical Co., Ltd. (Shanghai, China). The DA060X Nucleic Acid Extraction Kit (Magnetic Bead) and Proteinase K solutions were supplied by DaAn Gene (Guangzhou, China). Six Respiratory Pathogens Nucleic Acid Diagnostic Kit (S3066E 6RP) and Six Respiratory Pathogens Multiplex Nucleic Acid Diagnostic Kit (S3310E 6LRP) was purchased from Sansure Biotech Inc. (Changsha, China). 6× DNA loading buffer was purchased from Solarbio (Beijing, China). Gel-red (10000×) was purchased from Beyotime (Shanghai, China). SYBR Gold (10000×) was purchased from Thermo Fisher Scientific (CA, USA). Protein staining used the Coomassie brilliant blue G250 solution in BL524A Bradford Protein Assay Kit (Biosharp Life Sciences, Beijing, China). HRP-TMB chromogenic system was adopted from an ELISA kit (D711115-0096, Sangon Biotech).

#### 1.2 Clinical samples

This study involved the analysis of human clinical samples for the detection of RSV, HRV, ADV, MP, and SP. The samples were collected and provided by the Seventh Affiliated Hospital of Sun Yat-sen University. The ethics committee at the Seventh Affiliated Hospital of Sun Yat-sen University approved the study protocols (KY-2022-017-01). All procedures involving human participants were conducted in accordance with the ethical standards of the institutional and national research committees. Clinically collected oropharyngeal swabs (for RSV, HRV, ADV and MP detection) were preserved in collection tubes containing guanidine based inactivating solution. Sputum samples (for SP detection) were pretreated upon collection by addition of 4% NaOH solution to ensure fully liquefaction. These specimens were sealed and transported for testing as soon as possible. Specimens scheduled for testing within 24 hours were stored at 4 °C, whereas those requiring longer storage were kept at –80 °C.

#### 1.3 RPA and CRISPR assays

For RPA assays, a lyophilized pellet was reconstituted with 1 μL of various concentrations of target, 1 μL of 10 μM forward primer, 1 μL of reverse primer, and 22 μL of nuclease-free water. Reaction was initiated by adding 2.5 μL of 280 mM magnesium acetate and incubated at 37 °C for 40 min using a LongGene Q2000C Real-time qPCR System (Hangzhou, China).

For CRISPR assays, reactions were performed in a final volume of 20 μL containing 2 μL of 10× HOLMES buffer, 0.5 μL of 10 μM LbCas12a, 0.5 μL of 10 μM crRNA, 0.5 μL of 10 μM reporter, 1 μL of target, and carrageenan at various final concentrations (0, 0.12, 0.20, 0.32, 0.40 w/v‰). Fluorescence signal was collected every 30 s at 37 °C for 50 min using a LongGene Q2000C Real-time qPCR System.

For cis-cleavage validation, carrageenan was added to a final concentration of 0.2 w/v‰ for 5% PAGE analysis. And real-time fluorescence using target probes was assessed in a 20 μL system comprising 1× HOLMES buffer, 10 nM LbCas12a, 10 nM crRNA, 500 nM probe, and 0 or 0.01 w/v‰ carrageenan. RNP-target interaction validation was performed in a 20 μL system comprising 1× HOLMES buffer, 500 nM LbCas12a, 500 nM crRNA, 500 nM split-target probe, and 0 or 0.2 w/v‰ carrageenan. Probes were both pre-annealed with the following program: 90 °C for 5 min, followed by gradual cooling to 20 °C in 2 °C steps with a 30 s hold at each step, and a final hold at 20 °C for 3 min.

#### 1.4 Gel electrophoresis

For agarose gel electrophoresis, 5% gels were pre-doped with 1× Gel-red. For PAGE analysis, 5% gels were stained with 3× Gel-red for ~30 min after electrophoresis. Samples were mixed with 6× DNA loading buffer to achieve a final concentration of 1× and then used for electrophoresis. For RT-RPA products, 10 μL of the RPA products were mixed with 2 μL of proteinase K and incubated at 37 °C for 15 min to eliminate binding proteins. The EMSA assay was performed with a 10 μL of reaction system containing 500 nM LbCas12a, 500 nM crRNA, and either 0 or 0.2 w/v‰ carrageenan. Samples were incubated at 37 °C for either 1 or 10 min, after which they were analyzed using a 5-15% gradient polyacrylamide gel. The gel was stained with 1× SYBR Gold for 20 min and imaged to visualize nucleic acids, and then stained with Coomassie brilliant blue G250 for 2 h to visualize proteins.

#### 1.5 Molecular Docking

For simulation analysis, the structure of LbCas12a was obtained from the RCSB Protein Data Bank (PDB ID: 8Y03)(Chen et al., 2025), and an 8-mer κ-carrageenan ligand was constructed using the CDOCKER module in BIOVIA Discovery Studio. Molecular docking was performed under the CHARMm force field to generate multiple binding poses, which were then ranked using the CDOCKER energy scoring function (CDOCKER energy and COCKER interaction energy). The pose with the highest score was selected as the representative binding conformation.

#### 1.6 Fabrication of the POCT platform

The eight-channel microfluidic chip was modeled using SolidWorks, comprising eight peripheral detection chambers and eight capillary channels connected to a central injection port (**Fig. S8**). The chip was manufactured using 3D printing with NOVA3D HR-78T resin (Shenzhen, China) on an Anycubic Photon D2 printer (Shenzhen, China).

The portable device was developed based on our previous work(Zhou et al., 2022) with sight modifications. It primarily comprises: an adapter for mounting a smartphone (118.7 mm × 81.0 mm × 18.6 mm), a dark box (65.2 mm × 72.4 mm × 93.8 mm), a filter (520 ± 10 nm, Xinyi Photoelectronics, Shenzhen, China), two LEDs (470 nm) with a controlling PCB, and an aluminium oxide ceramic heating plate (35.0 mm × 35.0 mm) with a temperature control module (40.5 mm × 48.5 mm). The adapter and dark box were manufactured using Multi-Jet Fusion Nylon (HP Inc., CA, USA) on an HP Jet Fusion 3D 3200 printer (HP Inc., CA, USA).

#### 1.7 Clinical sample analysis using qPCR

The swab preservation solution and pretreated sputum solution were transferred for nucleic acid extraction. Nucleic acid extraction was performed *via* a magnetic beads-based method using the DA060X Nucleic Acid Extraction Kit (DaAn Gene) on an accompanying fully automated

Nucleic Acid Extraction Instrument (Smart 32 Plus, DaAN Gene). Briefly, 300 μL of the samples were mixed with 20 μL of Proteinase K solution and transferred onto the reagent-prepackaged plate. The plate was loaded onto the instrument and executed an automated protocol comprising lysis, magnetic bead binding, washing, elution, and magnetic bead removal to yield a purified nucleic acid solution.

For RSV, HRV, ADV and MP detection, the extracted nucleic acid was tested with the Six Respiratory Pathogens Nucleic Acid Diagnostic Kit (S3066E 6RP, Sansure). According to the protocol, 43.5 μL of PCR reaction premix, 1.5 μL PCR of Polymerase mixture and 5 μL of sample was mixed and underwent qPCR analysis on an ABI 7500 qPCR system (Thermo Fisher Scientific). The positive criterium was defined as $Ct \leq 40$.

For SP detection, the extracted nucleic acid was tested with the Six Respiratory Pathogens Multiplex Nucleic Acid Diagnostic Kit (S3310E 6LRP, Sansure). According to the protocol, 44 μL of PCR reaction premix, 1 μL PCR of Polymerase mixture and 5μL of sample was mixed. The positive criterium was defined as $Ct \leq 39$.

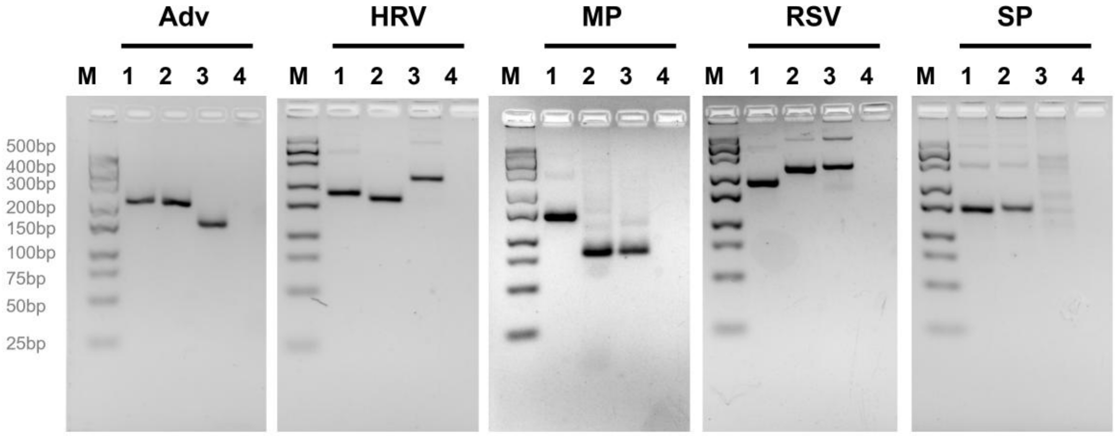



**Fig. S1** Agarose gel electrophoresis results of the RPA assay for Adv, HRV, MP, RSV and SP. Three primer pairs were specially designed for each target pathogen and evaluated for their amplification performance. RSV: respiratory syncytial virus; HRV: human rhinovirus; ADV: adenovirus; MP: *Mycoplasma pneumoniae*; SP: *Streptococcus pneumoniae*. Lane M: marker; Lane 1–3: resulting amplicons using primer pairs 1–3; Lane 4: blank control.

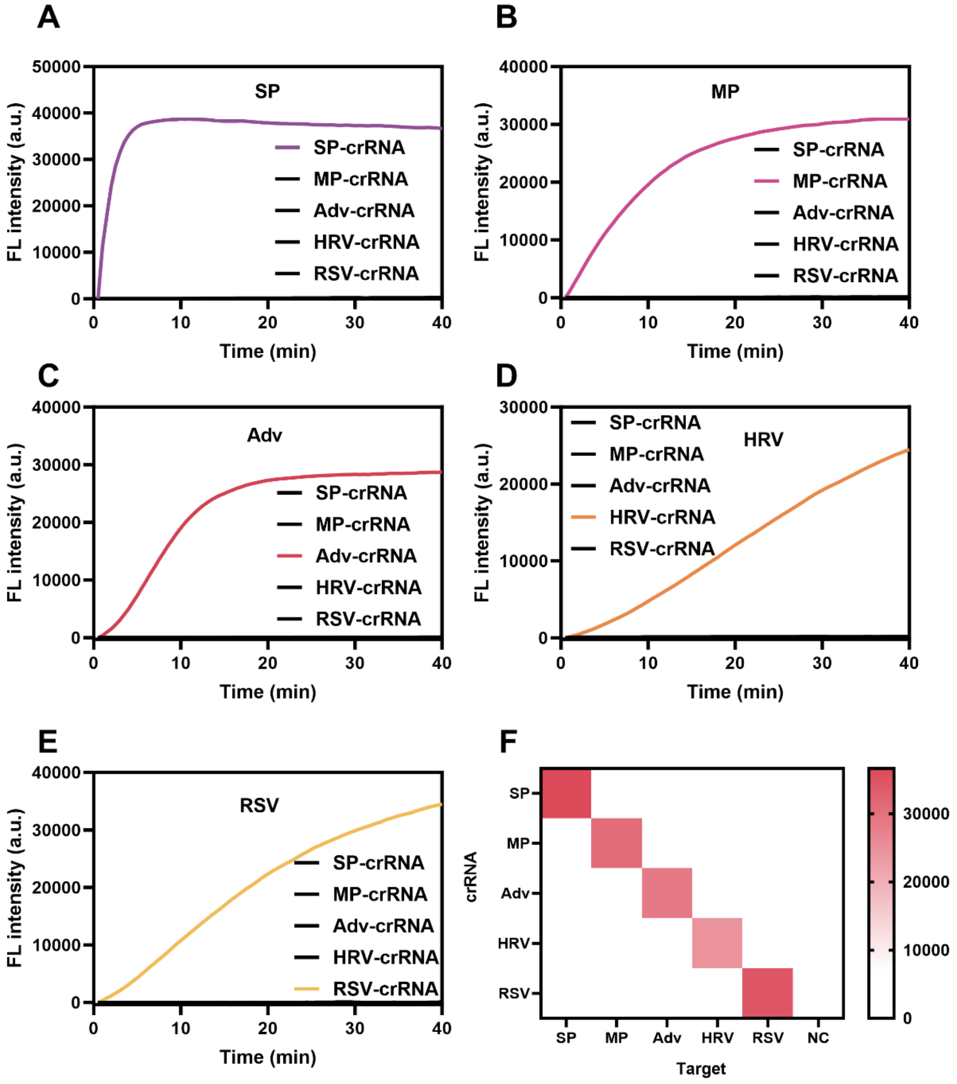


**Fig. S2** Specificity of the CRISPR assay for five respiratory pathogens. (A–E) Real-time fluorescence curves obtained from the CRISPR assays. (F) Heatmap showed the specificity of the CRISPR assay.

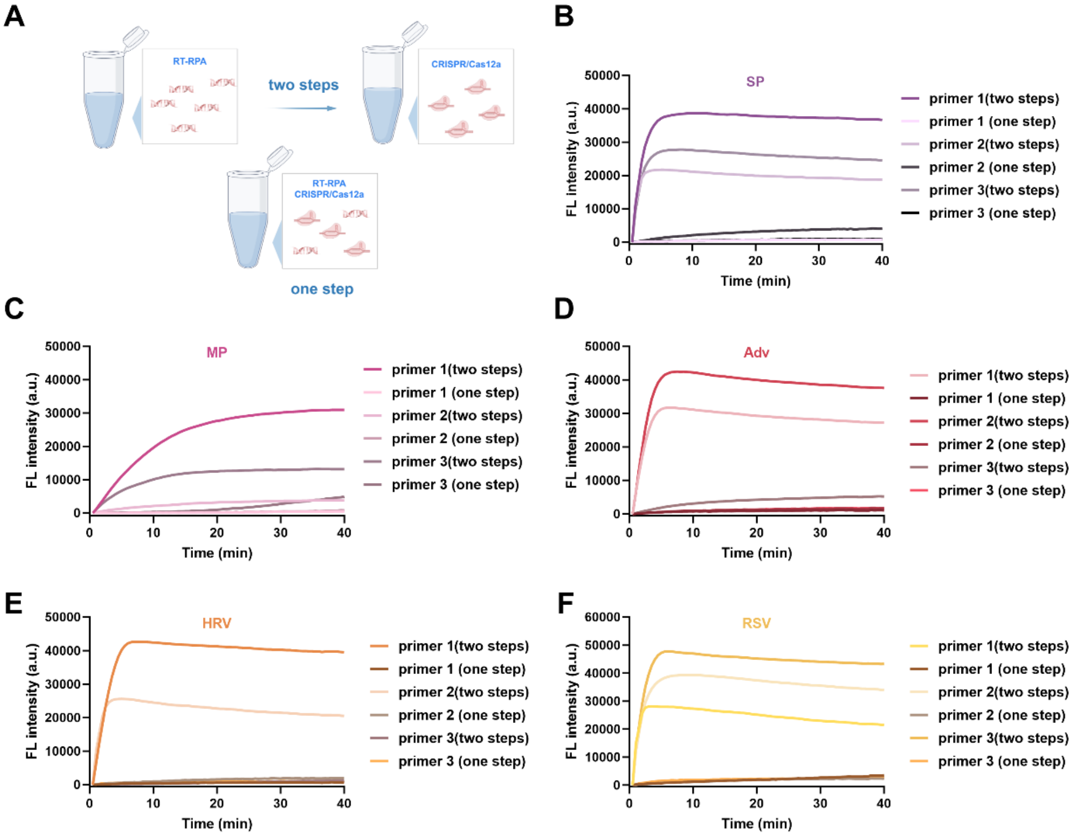



**Fig. S3** Comparison of two-step RPA–CRISPR assays and conventional one-step RPA–CRISPR assays. (A) Schematic illustration of the two-step RPA-CRISPR assay and conventional one-step RPA-CRISPR assay. (B–F) Real-time fluorescence curves of two-step RPA-CRISPR assays and conventional one-step RPA-CRISPR assays with different primer pairs for five respiratory pathogens. Conventional one-step RPA-CRISPR assays generally produced unnoticeable fluorescence signals. Based on these results, primer pair 1 was selected for the development of the carrageenan-mediated one-pot RPA-CRISPR assay towards specific detection of SP, MP and HRV, while primer pair 2 and primer pair 3 were selected for the development of the carrageenan-mediated one-pot RPA-CRISPR assay towards specific detection of ADV and RSV, respectively.

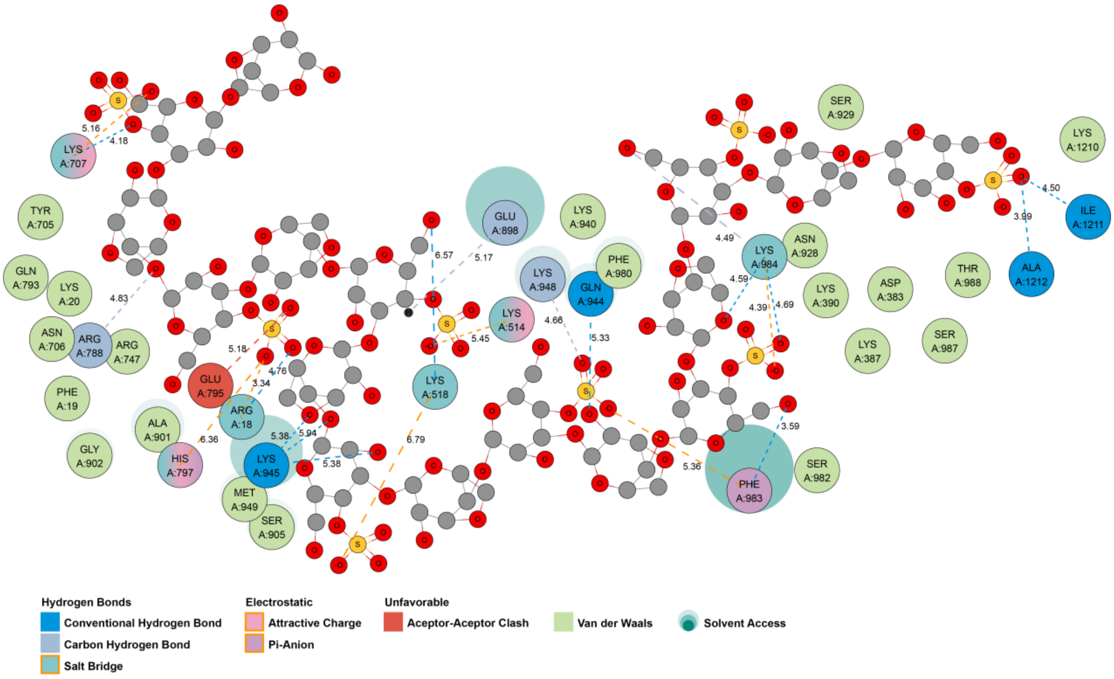


**Fig. S4** Predicted molecular interactions between κ-carrageenan and LbCas12a using Discovery Studio. Two-dimensional interaction map of the predicted binding mode of an 8-mer κ-carrageenan with LbCas12a, shows the residues involved in hydrogen bonding, electrostatic interactions, unfavorable contacts, van der Waals interactions, and solvent-accessible contacts. The map highlights the potential interaction sites between κ-carrageenan and the protein in the representative docking pose.

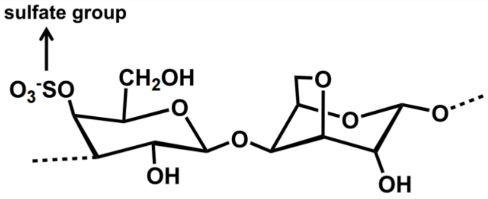


**Fig. S5** The chemical structures of κ-carrageenan.

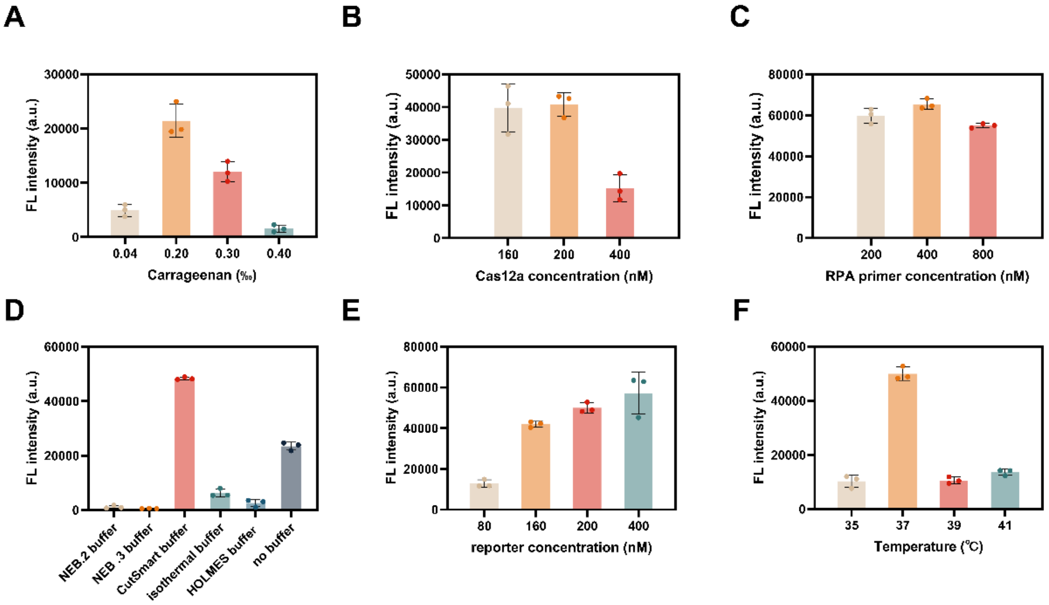


**Fig. S6** Optimization for the carrageenan-mediated one-pot RPA-CRISPR assay. (A–F) Optimization of carrageenan concentration (A), LbCas12a concentration (B), RPA primer concentration (C), buffers (D), reporter concentration (E) and reaction temperature (F), respectively. The optimal conditions were: 0.2 w/v‰ of carrageenan, 200 nM of LbCas12a, 400 nM of RPA forward/reverse primers, CutSmart buffer, 400 nM of reporter and 37 °C. Bar charts are presented as mean ± SD ($n = 3$).

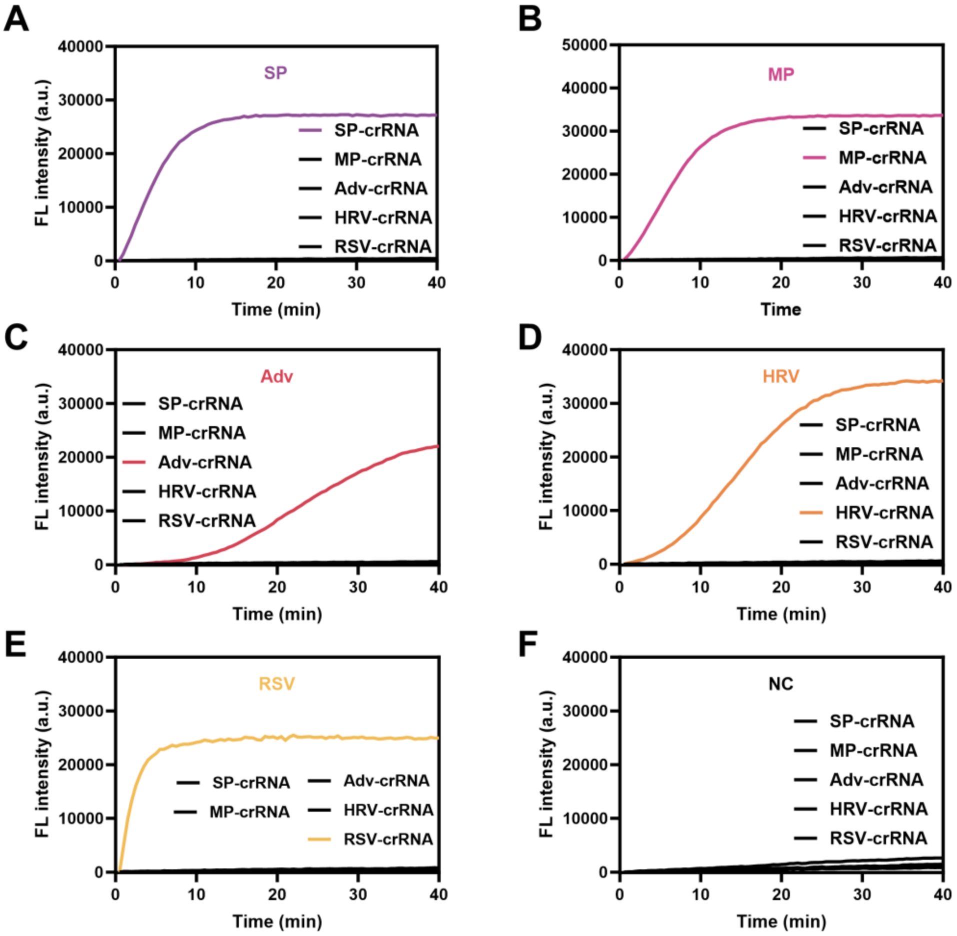


**Fig. S7** Specificity of the carrageenan-mediated one-pot RPA-CRISPR assay for detecting five respiratory pathogens and negative control respectively.

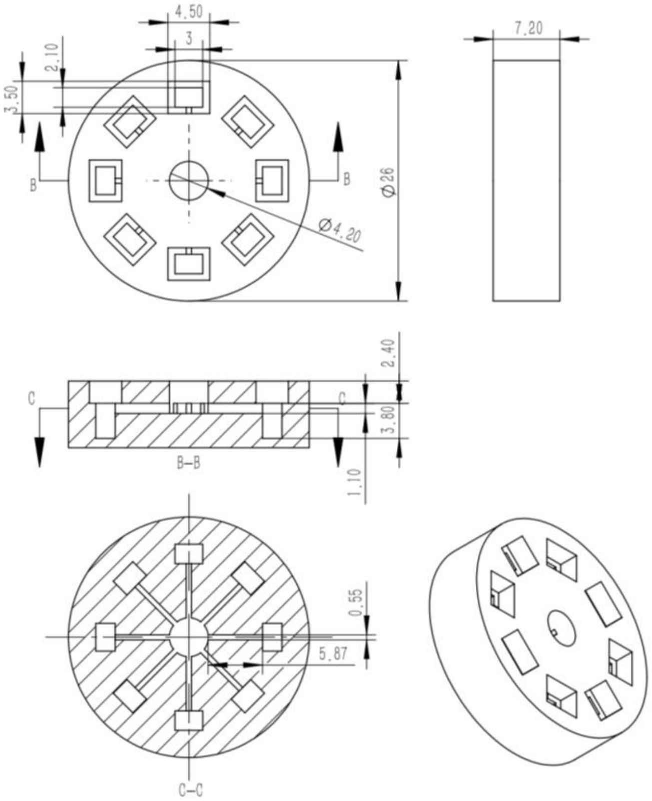


**Fig. S8** Three-view drawing of the eight-channel microfluidic chip (unit: mm).

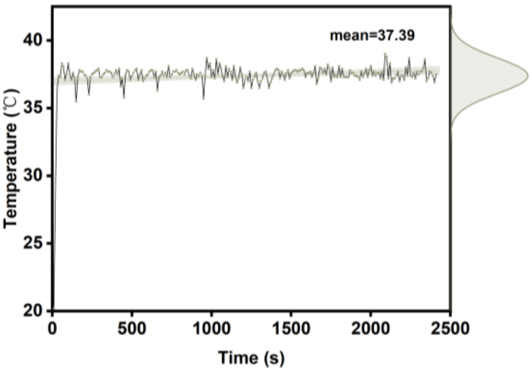


**Fig. S9** Temperature control module of the DMRS-based POCT platform maintains stable and consistent output temperature.

| DMRS | qPCR positive | qPCR negative | Total |
| --- | --- | --- | --- |
| Positive | 84 | 0 | 84 |
| Negative | 3 | 25 | 28 |
| Total | 87 | 25 | 112 |

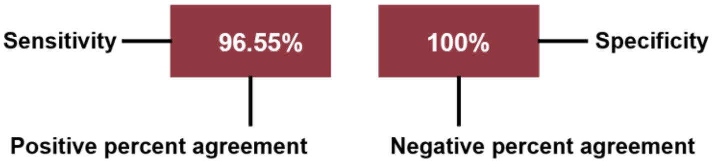


**Fig. S10** The four-fold contingency table summarizes the diagnostic performance of the DMRS-based POCT platform and qPCR in distinguishing mono-infection cases.

**Table S1** Sequences of primers for RPA assays (F: forward; R: reverse) (Hu et al., 2025; Li et al., 2022; Tan et al., 2024).

| RPA primer | Sequences (5’-3’) |
| --- | --- |
| MP-F1 | CTACTGTAACTGGTTGACCATATGCCTTACT |
| MP-R1 | CAGCAACTGCCATCCGTGGTACATATTCAAAC |
| MP-F2 | TGCCTTACTGTTCTCAGGCATGGTCAACAA |
| MP-R2 | CCAGCGGTTATTGTTAAAGGGTAGATCCTT |
| MP-F3 | CCTTACTGTTCTCAGGCATGGTCAACAAA |
| MP-R3 | ACCAGCGGTTATTGTTAAAGGGTAGATCC |
| Adv-F1 | GTTTTCCGTCCTTGCCTTCCTTCAACAGAACCG |
| Adv-R1 | GAAAGTATCAGCGGGTGGGCTCCGGGTCTTC |
| Adv-F2 | CGTTTTCCGTCCTTGCCTTCCTTCAACAGAACC |
| Adv-R2 | AAAGTATCAGCGGGTGGGCTCCGGGTCTTC |
| Adv-F3 | CTCGACGATGCGTTTTCCGTCCTTGCCTT |
| Adv-R3 | AAAGAAGCAAGCCAGAAAGACCAAGCAT |
| RSV-F1 | CTATATCCAAACATCATGAACATCTACACTAC |
| RSV-R1 | TTGAGATTGATTGAACTCTAACTAATGTCTATT |
| RSV-F2 | CTATATCCAAACATCATGAACATCTACACTACA |
| RSV-R2 | TAAGATTTATAGTATATGTATTGAATTGGCGGT |
| RSV-F3 | AACTACACACTATATCCAAACATCATGAACATC |
| RSV-R3 | AGATTTATAGTATATGTATTGAATTGGCGGTAT |
| HRV-F1 | CTAACCAGTTCATGACAACAGAAGATGAACAA |
| HRV-R1 | CCTATGCTATTGATCATAGTAGGGATGTTATTT |
| HRV-F2 | CAGTTCATGACAACAGAAGATGAACAATCC |
| HRV-R2 | TATTGATCATAGTAGGGATGTTATTTATAGGCA |
| HRV-F3 | CAATCACCATATCCATTGCTCCTATCAAATCAG |
| SP-F1 | TTAAAGACTCAAACCTTGAAACAGTAGATAAGG |
| SP-R1 | TTTAAGATTATCAATCACCTCTGCTTCAGTATG |
| SP-F2 | CTTAAAGACTCAAACCTTGAAACAGTAGATAAG |

| | |
| --- | --- |
| SP-R2 | CTTTAAGATTATCAATCACCTCTGCTTCAGTAT |
| SP-F3 | AATCAAACTCAAGAAATTAGCCAAGGAATTAAG |
| SP-R3 | CTTTTTGAAGTTCTTTTTGAGAGTTTTCAAGG |
| GAPDH -F | CCCCAAAGGCCAGGCTGTAAATGTCACCGG |
| GAPDH -R | GCCCAGGCCCCCAGCTACAGAAAGGTCAGC |

**Table S2** The target sequences of Adv, RSV, HRV, SP and MP(Li et al., 2022; Tan et al., 2024). The conservative sequences of five respiratory pathogens were cloned into pUC57 plasmids as simulated samples.

| Target | sequence (5’-3’) |
| --- | --- |
| Adv | CTCGACGATGCGTTTTCCGTCCTTGCCTTCCTTCAACAGAACCGGCGGC<br>TGGCTGAATCCCACTCCCACGATCACGGCATCTTCCTGGGGCATCTCTT<br>CGTCGGGGTCTACCTTGGTCACATGCTTGGTCTTTCTGGCTTGCTTCTTT<br>TTTGGAGGGCTGTCCACGGGGACCACGTCCTCCTCGGAAGACCCGGAG<br>CCCACCCGCTGATACTTTC |
| RSV | AACTACACACTATATCCAAACATCATGAACATCTACACTACACACTTCAT<br>CACACAAACCAATCCCACTCAAAATCCAAAATCACTACCAGCCACTATC<br>TGCTAGACCTAGAGTGCGAATAGGTAAATAAAACCAAAATATGGGGTAA<br>ATAGACATTAGTTAGAGTTCAATCAATCTCAACAACCATTTATACCGCCA<br>ATTCAATACATATACTATAAATCTTA |
| HRV | CCCCCAAACCCAGGACAACAAACCCTACCAATCACCATATCCATTGCTC<br>CTATCAAATCAGAGTTTTCAGGAGCTAGACAGGCCATTAAAGCTACCGC<br>ACAGGGTCTACCAGTGAGAATGCCTAGTGGGGCTAACCAGTTCATGAC<br>AACAGAAGATGAACAATCCCCGAATGTACTCCCAGGATTTCACCCCACC<br>AAACAGATCCATATACCTGGTGAAATCAAGACAATTATGGATATAGCTCG<br>GGTGGATTCGTTCATGCCTATAAATAACATCCCTACTATGATCAATAGCAT<br>AGGGGCTTACAACATCCCCATAACAGGTGGACATGACAACAAAAGAAT<br>AGTGGTCATACCTTTAGATACGAGTAACACTCTCTTCTCT |
| SP | CTTCTTAAAGACTCAAACCTTGAAACAGTAGATAAGGATGTCCTTGAAA<br>ACTCTCAAAAAGAACTTCAAAAAGCAGTTTTGTTCTTGGCAGATGAAA<br>AAGGCTCTGAGCATACTGAAGCAGAGGTGATTGATAATCTTAAAGA |
| MP | CTACTGTAACTGGTTGACCATATGCCTTACTGTTCTCAGGCATGGTCAAC<br>AAACAAACTGACGGGTTAAAGGATCTACCCTTTAACAATAACCGCTGGT<br>TTGAATATGTACCACGGATGGCAGTTGCTG |

**Table S3** crRNA sequences for Adv, RSV, HRV, SP and MP(Hu et al., 2025; Li et al., 2022; Tan et al., 2024).

| crRNA | Sequence (5’-3’) |
| --- | --- |
| Adv | GGGGUAAUUUCUACUAAGUGUAGAUUGGCUUGCUUCUUUUUUGGAGGGC |
| RSV | GGGGUAAUUUCUACUAAGUGUAGAUUGUGAUGAAGUGUGUAGUGUAGAU |
| HRV | GGGGUAAUUUCUACUAAGUGUAGAUUAGGCAUGAACGAAUCCACCCGAG |
| SP | UAAUUUCUACUAAGUGUAGAUUUCUUGGCAGAUGAAAAAGGCUCU |
| MP | UAAUUUCUACUAAGUGUAGAUACAAUAACCGCUGGUUUGAA |
| GAPDH | UAAUUUCUACUAAGUGUAGAUACCUCAGACCAGGGUGCGGU |

**Table S4** Sequences of the split-target probe for RNP-target interaction investigation.

| Probe | Sequence (5’-3’) |
| --- | --- |
| TS | FAM-ATGAACATCTACACTACACACTTCATCACACAAACCAATC |
| NTS1 | GATTGGTTTG |
| NTS2 | TGTGATGAAGTGTGTAGTGTAGATGTTCAT-BHQ1 |

**Table S5** Sequences of the target probe for the investigation of LbCas12a *cis*-cleavage.

| Probe | Sequence (5’-3’) |
| --- | --- |
| TS | FAM-ATGAACATCTACACTACACACTTCATCACACAAACCAATC |
| NTS | GATTGGTTTGTGTGATGAAGTGTGTAGTGTAGATGTTCAT-BHQ1 |
